# Intermittent Hypoxia and Changes in Heart Rate Variability in the Preterm Infant

**DOI:** 10.64898/2026.12.26.26371533

**Authors:** Robert Halliday, Murray Hinder, Sabrina Schaly, Alistair McEwan, Mark Tracy

## Abstract

**Aim:** To characterise autonomic responses to intermittent hypoxia (IH) episodes using heart rate variability (HRV) and to examine their association with intraventricular haemorrhage (IVH), retinopathy of prematurity (ROP), necrotising enterocolitis (NEC) and chronic lung disease (CLD).

**Methods:** Preterm infants, <34 weeks’ gestation, admitted to a single Neonatal Intensive Care Unit between January 2014 and December 2023 were included. Episodes of IH, defined as SpO_2_ <80% for ≥20 seconds, were detected from bedside monitors. HRV metrics (standard deviation of NN [normal RR] intervals [SDNN] and root mean square of successive differences [RMSSD]) were calculated for three contiguous equal epochs based on the duration of the IH episode.

**Results:** A total of 1,803 infants were included, of whom 1,521 had hypoxia episodes of sufficient duration with complete ECG recordings suitable for analysis. SDNN and RMSSD differed significantly across epochs (all p < 0.001). Relative to the pre-episode epoch, SDNN was 18% lower during hypoxia and 45% lower afterwards, while RMSSD was 14% lower during hypoxia and 41% lower afterwards. The lowest HRV values occurred post-episode. The post-episode reduction was present across all gestational and postmenstrual age groups. Associations with IVH, NEC and ROP could not be reliably assessed because of low outcome prevalence. CLD developed in 213 (14.0%) infants; however, adding HRV from the three epochs to a model containing gestational age, birthweight, sex and number of IH episodes did not significantly improve model fit (joint test: SDNN p = 0.11; RMSSD p = 0.054).

**Conclusion:** IH in preterm infants is associated with reductions in HRV, with the post-episode reduction present across all gestational and postmenstrual age groups. The greatest reduction occurred following resolution of IH, consistent with delayed autonomic recovery. Although HRV changed consistently around IH, neither SDNN nor RMSSD was independently associated with CLD.

## Introduction

The predominant mechanism of intermittent hypoxia (IH) in the preterm infant is thought to be immature regulation of respiration accompanied by a degree of upper airway obstruction [1, 2]. Apnoea and/or hypoventilation cause a fall in oxygen saturation, which in turn triggers a reflex bradycardia [3, 4]. Although this mechanism is physiologically plausible, additional mechanisms are likely to operate, either independently of or in concert with respiratory control [5]. Preterm infants have low pulmonary oxygen stores associated with a reduced functional residual capacity, contributing to IH [6].

Several studies have shown that significant IH (SpO_2_ <80%) is preceded by active exhalation resulting in decreased lung volume [7-9] rather than by hypoventilation. This adds evidence that pulmonary mechanics, including asymmetric inflation with changing ventilation-perfusion inequality, may play a larger role in IH than previously emphasised. In addition, the time course of IH, with fewer episodes in the first weeks of life followed by a peak at 4–6 weeks [10], is not easily reconciled with immaturity as the sole underlying cause.

If the primary mechanism of IH were immature respiratory control, then additional variations in physiological parameters such as heart rate might be expected. Also, bradycardia of sufficient magnitude to reach the usual definitions may be a relatively insensitive measure of heart rate variation. This raises the possibility of examining heart rate variability (HRV) in association with IH. HRV monitoring can potentially detect dysregulation due to alterations in physiological mechanisms associated with disease. A successful implementation of this technology is the HeRO monitor (Medical Predictive Science Corp, Charlottesville, VA, USA), which provides a calculated score from real-time monitoring of HRV metrics in preterm infants. This score can predict the risk of sepsis within the subsequent 24 hours, providing a useful lead indicator [11]. HRV correlates with stress and stress-related behaviours [12, 13]. HRV has also been associated with short- and long-term complications [14-16].

If many of the episodes of IH exhibited by preterm infants are not a result of hypoventilation and are not accompanied by bradycardia, then examination of heart rate variability may provide some insight into the degree of physiological disturbance associated with these episodes. Some authors have questioned the importance of IH. Although IH has been implicated, through multiple mechanisms, in adverse outcomes [6, 17], the importance of IH in the development of several short-term clinical outcomes in the preterm infant, such as IVH, NEC and ROP, has not been established. Some have suggested that only more prolonged or severe IH is associated with adverse outcomes [18]. If so, HRV may help distinguish benign from harmful episodes of IH.

Continuous real-time ECG monitoring with concurrent calculation of HRV metrics is now possible with the advent of high-fidelity physiological signal recording. Not only do such systems allow real-time data capture and statistical calculations, but they can also capture and display variations in vital signs that would previously have gone unrecorded or unnoticed.

Therefore, the aim of this study was to characterise autonomic responses to episodes of IH using HRV, and to examine their association with IVH, ROP, NEC and CLD in preterm infants.

## Methods

The dataset was constructed from a cohort of preterm infants cared for in the Neonatal Intensive Care Unit (NICU) located at Westmead Hospital, Sydney, Australia, between 3^rd^ January 2014 and 31^st^ December 2023. The clinical dataset is audited by a group of clinicians as well as at state level.

### Clinical dataset

The clinical dataset included gestational age (GA), birthweight, sex and date of birth to enable calculation of postmenstrual age (PMA). The outcome variables were defined as follows:

#### Necrotising enterocolitis (NEC)

- None
- Clinical: received treatment for NEC (includes suspending feeds, blood cultures and treatment with antibiotics).
- Proven: confirmed radiologically or at operation.

#### Retinopathy of prematurity (ROP)

The worst grade of retinopathy of prematurity (ROP) in either eye during the initial hospital admission.

- None seen: no changes seen
- Stage I: demarcation line present
- Stage II: ridge present
- Stage III: ridge with extra-retinal fibrovascular proliferation
- Stage IV: retinal detachment

#### Intraventricular haemorrhage (IVH)

The worst level of intraventricular haemorrhage (IVH) seen on either right or left side [19].

- None
- Grade 1: subependymal germinal matrix haemorrhage
- Grade 2: intraventricular haemorrhage with no ventricular dilatation
- Grade 3: intraventricular haemorrhage with ventricles distended with blood
- Grade 4: intraparenchymal haemorrhage

### Chronic lung disease (CLD)

The definition of chronic lung disease changed over the course of the study. At commencement, chronic lung disease was defined as a need for supplemental oxygen at 36 weeks’ postmenstrual age for infants born at less than 32 weeks’ gestation. From 2016, for infants born at less than 28 weeks’ gestation, this was supplemented by physiological testing with a protocol derived from the Shift Test [20] and Oxygen Reduction Test [21]. Infants born at 32–33 weeks’ gestation were not eligible for a diagnosis of CLD under this definition and were classified as not having CLD.

NEC, ROP and IVH were dichotomised, with NEC combining clinical and proven categories, ROP combining grades III and IV versus the other categories, and IVH combining grades 3 and 4 versus lesser grades.

### Physiological data

This dataset provides matched clinical and physiological data, which includes detected hypoxia episode characteristics. Oxygen saturation and ECG signals were obtained from bedside monitors (IntelliVue MX800, Philips Medical Systems, Böblingen, Germany) at 1 Hz using Masimo sensors (Masimo Corporation, Irvine, CA, USA) with the signal averaged over 8 seconds. The hypoxia episode characteristics were calculated using a custom-designed algorithm that traversed the physiological data stream, detecting and classifying IH episodes [22].

### Identification of IH episodes

The initial criterion for an episode was a fall in oxygen saturation below 80% for 10 seconds or longer, which is consistent with the definition used by other authors [23, 24]. Only hypoxia episodes occurring before 37 weeks’ postmenstrual age (PMA) were included in the analysis. A further restriction to episodes of at least 20 seconds was made because estimation of time-domain HRV metrics from very short recordings is known to produce unstable estimates and poor agreement with longer recording durations [25, 26]. The duration, minimum oxygen saturation, nadir heart rate, and desaturation area between the 80% threshold and the saturation curve were recorded for each episode.

### ECG signal processing and HRV analysis

For each hypoxia episode, ECG values, recorded at 500 Hz, were extracted for three contiguous epochs of equal duration. The episode epoch comprised the period during which oxygen saturation remained below 80%. The pre-episode epoch was defined as the immediately preceding segment of equal duration, and the post-episode epoch as the immediately following segment of equal duration after resolution of the hypoxia episode.

HRV estimates are dependent on window length, with random measurement error increasing as windows shorten [27]. Consequently, equal windows were chosen for each epoch, which is an approach recommended by the *Task Force of the European Society of Cardiology and the North American Society of Pacing and Electrophysiology* [28]. Episodes were removed when the analysis window for a subsequent episode overlapped the window of a previous episode.

R peaks were identified from each ECG recording and RR intervals were calculated using a customised high-speed algorithm [29]. Each resulting set of R-peak intervals was pre-processed by removing outliers and ectopic beats. RR intervals outside physiologically plausible limits (200–2000 ms) and ectopic beats identified by the detection algorithm were removed, with affected intervals replaced by linear interpolation before HRV calculation.

SDNN (standard deviation of NN intervals) and RMSSD (root mean square of successive differences) were calculated for each epoch. HRV calculations were implemented in-house using the definitions published by NeuroKit2 [30]. Because HRV metrics were calculated over short episode-specific windows, frequency-domain analyses were not performed, and interpretation was restricted to time-domain measures.

### Statistical analysis

SDNN and RMSSD are bounded below at zero with no upper limit, and their distributions were positively skewed, approximating a log-normal form. Both measures were therefore natural log-transformed before analysis. Linear mixed-effects models (R package lme4) [31] were fitted to log-transformed SDNN and RMSSD, with epoch (pre-episode, episode, post-episode) and episode duration as fixed effects, with F-tests for fixed effects and their denominator degrees of freedom obtained using lmerTest [32] with the Satterthwaite approximation. Episode duration was log_2_-transformed so that coefficients represent the effect of a doubling of duration. Random intercepts for infant and for episode nested within infant accounted for repeated measurements. Pairwise comparisons between epochs used Tukey adjustment. Episode duration was included as a covariate because HRV estimates depend on window length. To avoid pseudo-replication, data were collapsed to infant-level measures for the outcome analyses. For each infant, the mean log SDNN and mean log RMSSD were calculated within each epoch, and these infant-level means were used to examine associations with clinical outcomes.

Logistic regression models were developed to examine associations between HRV measures and clinical outcomes. Because of the low prevalence of IVH, NEC and severe ROP, multivariable modelling was restricted to CLD. Separate models were fitted for SDNN and RMSSD. Each model was adjusted for gestational age, birthweight, sex and number of hypoxia episodes, and included the infant-level mean log-transformed HRV value for each of the pre-episode, episode and post-episode epochs as three terms. Because epoch-specific values were expected to be highly correlated, multicollinearity was assessed using variance inflation factors, and the joint contribution of the three HRV terms was tested with a likelihood-ratio test against the model without them. Odds ratios are reported with 95% confidence intervals. For HRV terms, regression coefficients on the log scale were rescaled to give the odds ratio per doubling of the measure. Because gestational age and postmenstrual age are correlated, a joint model including both epoch × GA and epoch × PMA interactions was fitted to test whether each was associated with the epoch response independently of the other. P-values for the epoch × GA and epoch × PMA interaction tests were adjusted for multiple comparisons using the Holm method.

Statistical calculations were undertaken using R version 4.5.1 (2025) [33] with the emmeans package (Tukey adjustment) [34].

### Ethics

The study was conducted with the approval of the Sydney Children’s Hospitals Network Human Research Ethics Committee (2021/ETH00824). Consent was waived as the dataset was de-identified.

## Results

A total of 1,803 infants born at less than 34 weeks’ gestation between 3rd January 2014 and 31st December 2023 were included. Of these, 1,617 had hypoxia events. Brief episodes of hypoxia <20 seconds were excluded, resulting in 1,521 infants with complete data suitable for analysis. Total recording time was 839,744 hours. There were 72,243 IH episodes and a total of 216,729 SDNN and RMSSD measurements (three epochs per episode). Across all epochs, the median SDNN was 68.7 ms (95% CI 66.9–70.4) and the median RMSSD was 85.8 ms (95% CI 83.0–88.5). HRV increased with postmenstrual age (Figure 1), and its relationship with gestational age depended on epoch (**Table** 1; see maturity analysis below).

**Figure 1.**
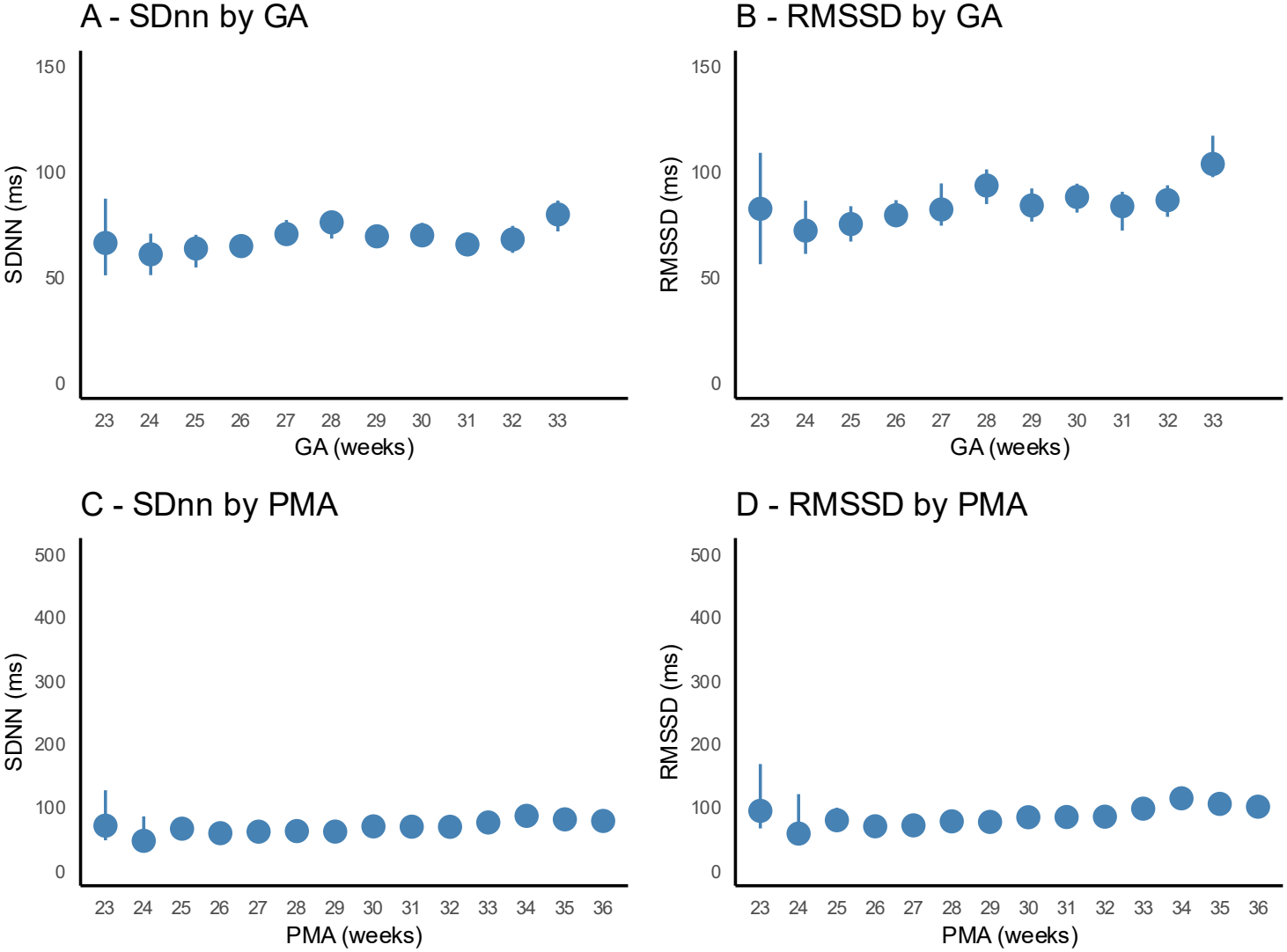
SDNN and RMSSD by GA and PMA with a) SDNN by GA, b) RMSSD by GA, c) SDNN by PMA, and d) RMSSD by PMA.

**Figure 2.**
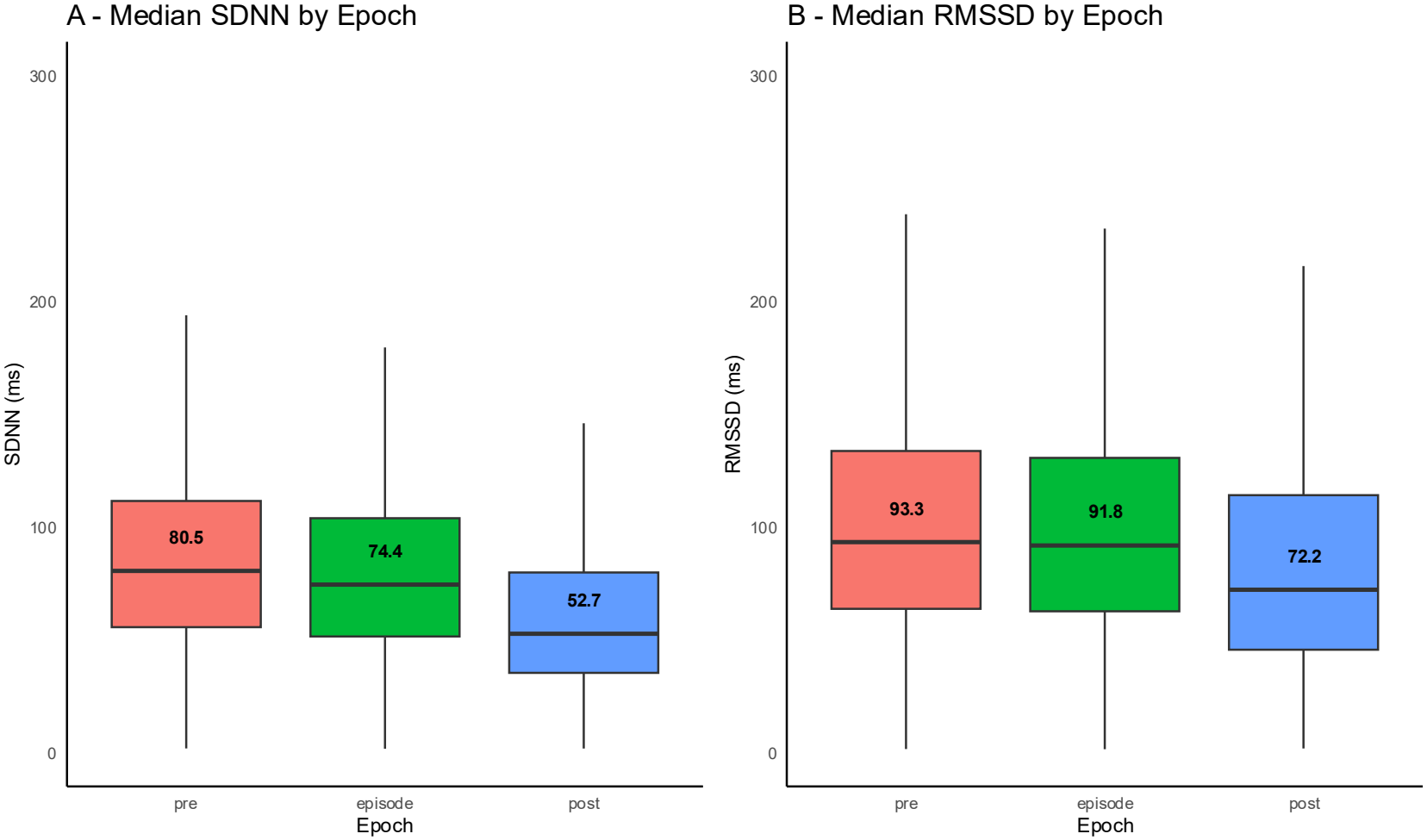
SDNN and RMSSD by pre-episode, episode, and post-episode epoch with a) the median SDNN by epoch and b) the median RMSSD by epoch. Values are unadjusted medians; estimates in the text are adjusted for episode duration.

**Table 1.** Ratio of HRV during and after IH episodes relative to the pre-episode epoch by GA and PMA groups.

| **Group** | **Episodes** | **SDNN episode/pre** | **SDNN post/pre** | **RMSSD episode/pre** | **RMSSD post/pre** |
|---|---|---|---|---|---|
| **GA (weeks)** |  |  |  |  |  |
| <28 | 42,658 | 0.77 (0.76–0.78) | 0.50 (0.49–0.51) | 0.80 (0.79–0.81) | 0.55 (0.54–0.55) |
| 28–31 | 24,155 | 0.89 (0.88–0.91) | 0.60 (0.59–0.61) | 0.95 (0.93–0.97) | 0.64 (0.63–0.66) |
| 32–33 | 5,430 | 0.98 (0.95–1.02) | 0.73 (0.70–0.76) | 1.03 (0.99–1.08) | 0.75 (0.72–0.78) |
| **PMA (weeks)** |  |  |  |  |  |
| <30 | 29,919 | 0.78 (0.77–0.79) | 0.50 (0.49–0.51) | 0.83 (0.81–0.84) | 0.56 (0.55–0.57) |
| 30–32 | 27,320 | 0.85 (0.83–0.86) | 0.56 (0.55–0.57) | 0.89 (0.87–0.91) | 0.60 (0.59–0.61) |
| 33–36 | 15,004 | 0.86 (0.84–0.88) | 0.63 (0.62–0.64) | 0.89 (0.87–0.92) | 0.63 (0.62–0.65) |

Estimated from linear mixed-effects models of log-transformed SDNN and RMSSD with epoch × age interactions, adjusted for episode duration. Values below 1 indicate lower HRV than pre-episode.
Ratios in the text are model estimates at specific ages (GA 24–33 weeks; PMA 28 and 36 weeks) and therefore differ from the band-level estimates shown here.

In linear mixed models adjusted for episode duration, SDNN (log-transformed) differed significantly across the pre-episode, episode, and post-episode epochs (F(2, 144,484) = 10,336.5, p < 0.001). Estimated marginal mean SDNN was 89.8 ms pre-episode (95% CI 87.0–92.6), 73.8 ms during the episode (71.5–76.1), and 49.1 ms post-episode (47.6–50.6). Relative to the pre-episode window, SDNN was 18% lower during the episode (ratio 0.82, 95% CI 0.81–0.83) and 45% lower after the episode (ratio 0.55, 95% CI 0.54–0.55). SDNN was also 33% lower post-episode than during the episode (ratio 0.67, 95% CI 0.66–0.67). All pairwise comparisons were significant (Tukey-adjusted p < 0.0001). Longer episodes had higher SDNN (a doubling of duration corresponded to a 31% increase), consistent with the dependence of SDNN on window length.

RMSSD (log-transformed) showed a similar pattern (epoch F(2, 144,484) = 5,325.6, p < 0.001). Estimated marginal mean RMSSD was 90.1 ms pre-episode (95% CI 86.8–93.5), 77.9 ms during the episode (75.0–80.8), and 53.2 ms post-episode (51.2–55.2). Relative to the pre-episode window, RMSSD was 14% lower during the episode (ratio 0.86, 95% CI 0.85–0.88) and 41% lower after the episode (ratio 0.59, 95% CI 0.58–0.60). RMSSD was also 32% lower post-episode than during the episode (ratio 0.68, 95% CI 0.67–0.69). All pairwise comparisons were significant (Tukey-adjusted p < 0.0001). Longer episodes had higher RMSSD (a doubling of duration corresponded to a 33% increase). The reduction during the episode was smaller for RMSSD (14%) than for SDNN (18%). For both measures, the lowest HRV values occurred in the post-episode epoch rather than during the hypoxia episode itself.

The HRV response to hypoxia depended on maturity (epoch × GA and epoch × PMA interactions, all Holm-adjusted p < 0.001). The reduction during the episode diminished with increasing gestational age: the SDNN episode/pre-episode ratio was 0.72 (95% CI 0.71– 0.74) at 24 weeks, 0.84 (0.83–0.85) at 28 weeks and 0.98 (0.96–1.00) at 32 weeks, and no reduction was evident in infants born at 32–33 weeks during the episode (SDNN 0.98, 0.95– 1.02; RMSSD 1.03, 0.99–1.08; **Table** 1). With increasing PMA the reduction was also smaller (SDNN episode/pre ratio 0.79 at 28 weeks and 0.91 at 36 weeks) but persisted across the range studied (<37 weeks). Post-episode HRV was lower than pre-episode at every gestational and postmenstrual age examined (post/pre ratio 0.47–0.71 for SDNN and 0.51–0.74 for RMSSD across GA 24–33 weeks), although the reduction was smaller in more mature infants (Table 1). In a joint model including both interactions, epoch × GA and epoch × PMA both remained significant (SDNN: F = 220 and 53; RMSSD: F = 212 and 21; all p < 0.001), although the epoch × GA interaction was substantially stronger for both measures, particularly RMSSD.

Because infants contributed multiple episodes, the association between HRV and clinical outcomes was assessed at the infant level using each infant’s mean log SDNN and mean log RMSSD within each epoch (**Figure 3**).

**Figure 3.**
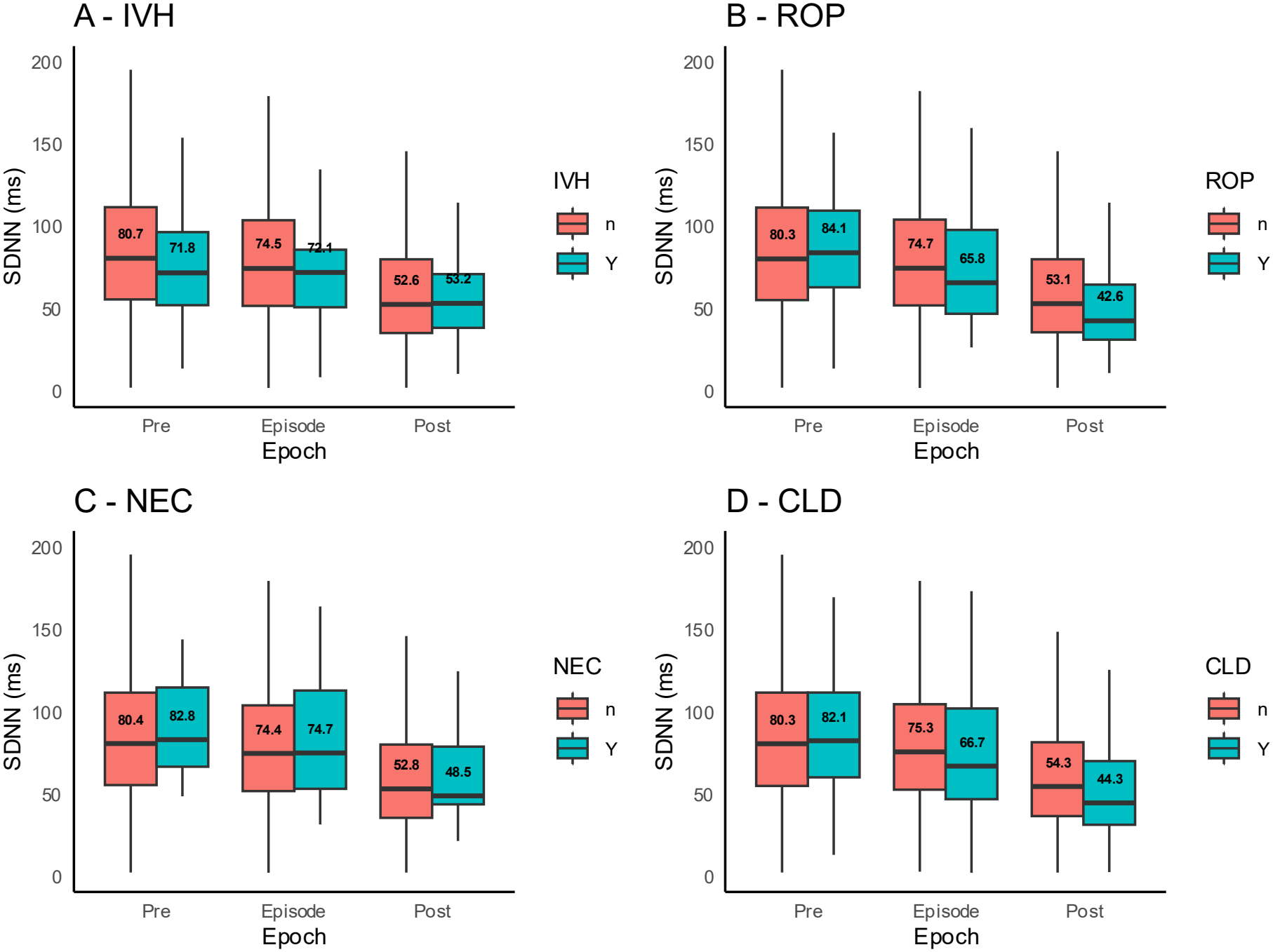
SDNN by epoch and outcome: a) IVH, b) ROP, c) NEC, and d) CLD.

As the numbers of infants developing severe IVH (n = 31), ROP (n = 73), and NEC (n = 56) were small, outcome analysis focused on CLD. Of the 1,521 infants with complete clinical and HRV data, 213 (14.0%) developed CLD. Adding pre-episode, episode and post-episode HRV to a model containing GA, birthweight, sex and episode count did not significantly improve fit (SDNN: χ^2^(3) = 6.01, p = 0.11; RMSSD: χ^2^(3) = 7.65, p = 0.054). Variance inflation factors were < 5 for all terms (maximum 4.36). Per doubling, higher pre-episode HRV was associated with higher odds of CLD for both measures (SDNN: OR 1.58, 95% CI 1.05–2.38; RMSSD: OR 1.57, 1.10–2.24), whereas lower episode HRV was associated with CLD only for RMSSD (OR 0.70, 0.50–0.97); the SDNN episode term was not significant (0.69, 0.47–1.02), and neither post-episode term was associated with CLD (SDNN 0.97, 0.70–1.33; RMSSD 0.95, 0.72–1.26). The opposite directions of the pre-episode and episode coefficients are consistent with a larger fall in HRV during the episode being associated with CLD, although these terms were correlated, and the joint test was not significant.

## Discussion

In this study, the observed reductions in both SDNN and RMSSD suggest that IH is accompanied by acute alterations in autonomic cardiovascular regulation. The concordant changes across both metrics indicate that IH may influence both overall heart rate variability and short-term beat-to-beat control [35]. The agreement between these indices strengthens confidence that the observed changes reflect a genuine autonomic response rather than a metric-specific effect.

Surprisingly, the greatest reduction in both SDNN and RMSSD occurred in the post-episode period rather than during the hypoxia episode itself. This suggests that restoration of oxygen saturation may not immediately correspond to recovery of autonomic control. One possible explanation is that recovery from hypoxia involves persistent alterations in autonomic balance, chemoreceptor activation, or cardiovascular regulation that continue beyond the desaturation episode [36, 37]. Alternatively, the post-episode period may represent a compensatory physiological response following intermittent hypoxia stress.

A doubling of episode duration was associated with a 31% increase in SDNN. Episode duration was strongly associated with measured HRV. While this likely reflects the known dependence of HRV estimation on recording duration, it may also suggest that longer episodes provide greater opportunity for manifestation of physiological variability than very brief desaturation episodes. This finding highlights the importance of accounting for epoch duration when interpreting HRV responses associated with IH.

The association between HRV and clinical outcomes was also investigated. Although HRV changed consistently around IH episodes, the magnitude of HRV disturbance did not explain subsequent development of chronic lung disease. This suggests that autonomic responses to individual hypoxia episodes may reflect acute physiological adaptation rather than the cumulative mechanisms through which IH contributes to chronic respiratory morbidity.

It should not, however, be suggested that IH is intrinsically benign. Because the infants were cared for in an intensive care setting with clinical staff present, brief self-resolving episodes, either below alarm thresholds or resolved before a clinician attended, probably did not prompt any intervention. More prolonged episodes or those with greater desaturation would have resulted in action to terminate or reduce their duration and severity, which may modify or mask the more severe episodes, leaving the less severe ones available for study.

Similarly, the post-episode epoch may partly reflect the clinical response to the episode, such as tactile stimulation, handling, suction or increased oxygen, as well as reflex tachycardia during recovery, each of which could reduce HRV independently of any intrinsic autonomic recovery process; as interventions were not recorded, their contribution could not be assessed.

These findings suggest that IH is associated with measurable autonomic alterations. Further work incorporating simultaneous respiratory measurements is required to determine whether these autonomic responses contribute to the pathophysiology of IH independently of apnoea.

A strength of this study is its large dataset, comprising 1,521 infants and 72,243 IH episodes. However, the retrospective design and single-site setting are limitations. Because of the size of the dataset a comprehensive assessment of the accuracy of R-peak detection was not undertaken in this study. However, the algorithm used has been assessed for accuracy against other algorithms on two different data sets. As many of the episodes were brief, a small number of variations in R-R intervals could have a significant effect on calculated metrics.

Although both SDNN and RMSSD were examined, other measures of autonomic function, including frequency-domain and non-linear HRV metrics, were not evaluated. Consequently, the observed reductions in HRV cannot be attributed to specific branches of autonomic control. Associations with IVH, NEC and ROP could not be assessed because of low outcome prevalence. Analytical limitations include limited power, collinearity among HRV windows, shared variance with gestational age, and the lack of adjustment for episode duration in infant-level measures.

Future studies will examine whether the magnitude of HRV change is related to the severity of hypoxia episodes, as measured by duration, oxygen saturation nadir and cumulative desaturation burden. They will also assess whether episode severity is associated with the time taken for HRV to return to pre-event or normal values. Such analyses may help identify thresholds beyond which IH is associated with clinically relevant autonomic disturbance.

## Conclusion

IH episodes in preterm infants are associated with significant reductions in heart rate variability, consistent with an acute autonomic response to hypoxia. Reductions in both SDNN and RMSSD were greatest after the IH episode resolved, suggesting that autonomic recovery may be delayed relative to restoration of oxygen saturation. When the three epochs were tested jointly, neither SDNN nor RMSSD was significantly associated with chronic lung disease after adjustment for clinical risk factors, although some individual epoch terms were. Further studies are required to determine whether the magnitude of autonomic disruption is related to IH episode severity or longer-term outcomes.

## Abbreviations

CI: Confidence interval
CLD: Chronic lung disease
ECG: Electrocardiogram
GA: Gestational age (completed weeks)
HRV: Heart rate variability
IH: Intermittent hypoxia
IVH: Intraventricular haemorrhage
NEC: Necrotising enterocolitis
NICU: Neonatal intensive care unit
NN: Normal-to-normal intervals: the intervals between successive normal heartbeats (ms)
OR: Odds ratio
PMA: Postmenstrual age (weeks)
RMSSD: Root mean square of successive differences between normal RR intervals (a time-domain HRV measure reflecting short-term variation)
ROP: Retinopathy of prematurity
RR interval: Time between successive ECG R peaks
SDNN: Standard deviation of normal RR intervals (a time-domain HRV measure reflecting overall variability)
SpO_2_: Peripheral oxygen saturation

## Statements

### Author contributions

Robert Halliday: Conceptualisation, methodology, software development, writing of the original draft, review and editing.

Murray Hinder: Conceptualisation, methodology, review, editing and final approval. Sabrina Schaly: Writing, review, editing and final approval.

Alistair McEwan: Conceptualisation, writing, review, editing, supervision and final approval.

Mark Tracy: Conceptualisation, writing, review, editing, project administration, supervision and final approval.

### Funding / financial disclosure

The authors received no specific funding for this work other than a PhD Australian Government Research Training Program (RTP) Scholarship awarded to Robert Halliday.

### Competing interests

The authors have no competing interests to declare.

### Ethics approval and consent

The study was approved by the Sydney Children’s Hospitals Network Human Research Ethics Committee (2021/ETH00824). As the dataset was de-identified, individual patient consent was waived.

### Data availability

The datasets analysed during the current study are not publicly available because they comprise unit-record patient physiological and clinical data held under NSW Health data governance requirements and the conditions of approval of the Sydney Children’s Hospitals Network Human Research Ethics Committee (2021/ETH00824). De-identified data are available from the corresponding author on reasonable request, subject to approval by the Human Research Ethics Committee and the relevant data custodians.

## Acknowledgements

We acknowledge funding support from a PhD Australian Government Research Training Program (RTP) Scholarship awarded to Robert Halliday. The funders had no role in study design, data collection, data analysis, data interpretation, or writing of the manuscript.

## Notes

### Competing Interest Statement

The authors have declared no competing interest.

